# Trajectories of inflammatory markers in mechanically ventilated critically ill patients

**DOI:** 10.64898/2026.12.11.26370122

**Authors:** Chris P. Verschoor, Dessi Loukov, Jennie Johnstone, Kyle E. Novakowski, Avee Naidoo, Netusha Thevaranjan, Michael G. Dorrington, Mohammad M. Malik, Daphnée Lamarche, Maureen O. Meade, John C. Marshall, François Lauzier, Emmanuel Charbonney, Tim Karachi, Michael G. Surette, Diane Heels-Ansdell, Ben Bolker, Nicole Zytaruk, Deborah J. Cook, Dawn ME Bowdish, the PROSPECT Investigators and the Canadian Critical Care Trials Group

## Abstract

Although the dysregulation of immune and inflammatory systems is known to play a key role in health outcomes during critical care, trajectories of key molecular biomarkers are not well described. Using a comprehensive panel of 15 measures including serum cytokines (GM-CSF, IL-10, IL-12p70, IL-17α, IL-1β, IL-4, IL-23, IL-6, and TNF), C-reactive protein (CRP), nucleic acids (cell-free, mitochondrial, bacterial DNA), whole blood endotoxin activity (EAA) and leukocyte concentrations, we sought to test the hypothesis that the trajectories of immune and inflammatory biomarkers over the course of admission would be associated with adverse outcomes of mortality and length of stay in an intensive-care unit (ICU). In a cohort of critically ill and mechanically ventilated patients (n=37) admitted to one of three medical-surgical ICUs in Hamilton, Ontario, Canada, we show that admission levels of biomarkers were weakly associated with ICU length of stay and mortality and none were significantly associated after adjustment for multiple-testing. In contrast, persistently elevated IL-6 was significantly associated with a great risk of death (standardized odds ratio [95% CI]: 4.71 [1.65 , 23.32]; IL-10 levels were associated with a greater risk of death but this was not significant (2.09 [0.96 , 5.74]). Persistently elevated IL-6 and IL-10 levels were also associated with a longer ICU length of stay (standardized incidence rate ratio [95% CI]: IL-6, 1.41 [1.13 , 1.78]; IL-10, 1.34 [1.08, 1.64]). These results suggest that the trajectory of immunomodulating cytokines is an important correlate of health outcomes among mechanically ventilated patients. The finding that poorer outcomes were more common in those whose concentrations of IL-6 and IL-10 failed to decline over the ICU admission suggests that an active immune response remains a key factor linked to patient outcomes following critical illness.

## Introduction

Dysregulated immune responses are a major contributor to mortality among critically ill patients. Hyperinflammatory responses contribute to acute respiratory distress syndrome (ARDS), systemic inflammatory response syndrome (SIRS) and organ failure, while hypo-inflammatory responses confer susceptibility to infection (1–3). Animal models indicate that levels of inflammatory cytokines predict mortality in sepsis and trauma; however, it is unclear whether in humans elevated cytokines at the time of initial insult or change in cytokine levels over the course of a critical illness contributes to overall acuity and subsequent outcomes (4–6).

The conceptual model of inflammatory responses during care for trauma or infection is that excessive inflammation leads to ARDS or multiple organ dysfunction, potentially accompanied by a period of prolonged immunosuppression, during which the patient is susceptible to nosocomial infections (7). A general theme has emerged: abnormally high levels of cytokines associated with vascular permeability and systemic inflammation at the time of admission, and importantly, the persistence of those high levels over the course of admission, are significantly associated with the risk of mortality, organ dysfunction and other critical outcomes, irrespective of the underlying illness (8–12). Paradoxically, elevated levels of molecules commonly associated with anti-inflammatory actions, such as IL-10 (13), have also been similarly implicated in poor outcomes of critically ill patients (14). Taken together, these studies suggest that the trajectory of biomarkers associated with the regulation of inflammation – in other words, the return of the concentrations of those molecules back to their homeostatic levels is associated with overall outcomes. Few longitudinal studies have tested this hypothesis.

Here, we report findings from a prospective study of mechanically ventilated, critically ill patients, where 15 circulating inflammatory-related cytokines and bacterial products were measured over the course of admission to the intensive care unit (ICU). We sought to test the hypothesis that the trajectories of immune and inflammatory biomarkers over the course of admission would be associated with adverse outcomes of mortality and length of stay. Specifically, we evaluated whether immunological biomarkers exhibiting a decline in concentration over the course of severe illness would be most strongly associated with favourable patient outcomes.

## Materials and Methods

### Study population

This prospective, observational study of patients in 3 tertiary care medical-surgical ICUs in Hamilton, Ontario, Canada was nested within a larger clinical trial (PROSPECT, NCT02462590). PROSPECT enrolled ICU patients expected to be mechanically ventilated for ≥72 hours showing that daily administration of the probiotic *Lactobacillus rhamnosus* GG did not influence patient outcomes when compared to placebo (15). Ethics approval was obtained by the Hamilton Integrated Research Ethics Board (HiREB # 15-322). Written informed consent was obtained from the patient or the patient’s substitute decision maker. Recruitment to this mechanistic sub-study spanned from October 22, 2013 to June 2, 2014 with identical exclusion and inclusion criteria. The first 41 patients recruited in the 3 participating centers in Hamilton, Ontario comprised the population involved in this sub-study. Per protocol, Hamilton Research Coordinators obtained peripheral venous blood drawn into coagulant-free and K_2_EDTA anti-coagulant vacutainers on the day of enrolment, then each Monday, Wednesday and Friday during the ICU stay for the first 30 days, then Tuesday and Thursday thereafter for a maximum of 60 days. Samples were packaged in biohazard-safe material and couriered via an inter-hospital specimen transport system to the McMaster Immunology Research Centre Laboratory of Dr. Dawn Bowdish. Coagulant-free blood was allowed to clot for at least one hour followed by centrifugation for 10 mins at 1500 x g. Serum was subsequently aliquoted and cryopreserved at -140°C.

Patients were prospectively assessed for the development of infections at enrollment and daily thereafter in the ICU by the Research Coordinator in collaboration with the Site Investigator, by reviewing clinical notes, microbiology, laboratory, radiology and other test results (16). These documents were adjudicated in duplicate at the trial Methods Centre. For this substudy, our primary outcome was mortality in the ICU or after transfer to the ward, and our secondary outcome was length of stay in the ICU. Patient characteristics collected included age, sex, primary diagnosis, Acute Physiology and Chronic Health Evaluation II (APACHE II), and location prior to ICU admission.

### Measurements of circulating molecules

Endotoxin measurements were performed using the endotoxin activity assay (EAA, Spectral Medical Inc., Ontario, Canada) in K_2_EDTA anti-coagulated blood within three hours of collection according to manufacturer’s recommendations. EAA values can be divided into low (0-0.39), intermediate (0.4-0.59) and high (≥0.6) categories based on assay results. C-reactive protein (CRP) was measured in serum by sandwich ELISA using the monoclonal capture and detection antibody clones C5 (#ab8279) and C6 (#ab24462, Abcam INC., Ontario, Canada), respectively, and using native, purified CRP as a standard (Aviva Systems Biology Corp., California, USA). Serum cytokines (GM-CSF, IL-10, IL-12p70, IL-17, IL-1β, IL-4, IL-23, IL-6, and TNF) were measured by the Milliplex MAP Human High Sensitivity T Cell kit (Millipore, Ontario, Canada) according to manufacturer’s recommendations. For nucleic acid quantification, total DNA was extracted from serum using the Genomic DNA Mini Kit (Geneaid, Taiwan). Cell-free DNA (cfDNA) was measured using the QuantiFluor dsDNA system (Promega, Wisconsin, USA) according to manufacturer’s recommendations. Mitochondrial DNA (mtDNA) levels were estimated by measurement of mitochondrial NADH dehydrogenase (MT-ND1) by quantitative PCR using GoTaq qPCR Master Mix (Promega, Wisconsin, USA) according to manufacturer’s recommendations. Standard curves were prepared using purified mitochondrial DNA, and primer sequences are as follows: F-5’ATACCCATGGCCAACCTCCT, R-5’GGGCCTTTGCGTAGTTGTAT. Bacterial DNA (bDNA) was measured using quantitative PCR, amplifying the variable region 3 of the 16S rRNA gene with 341F and 518R universal primers and quantitating using standard curves of purified bacterial DNA as previously published (17).

### Statistical analysis

Continuous data was summarized as the median and interquartile range, and categorical data as the count and frequency. Correlation amongst measures were quantified following log-transformation using Pearson’s correlation. To determine the trajectory of each measure over the course of admission, we fit a linear mixed model with BOBYQA optimizer using the “lme4” package in R where each natural log-transformed measure was standardized so that the mean was 0 and standard deviation was 1 in the entire cohort, and then regressed on the fixed effect of day of collection (i.e., trajectory), a random slope for day and a random intercept for patient; only survivors were included in this analysis as to best approximate a return to a homeostatic state,. P-values were calculated using the Kenward-Roger approximation and adjusted for multiple-testing (i.e., q) using the Benjamini-Hochberg approach for controlling false discovery rate (FDR). Patient-specific trajectories were calculated using a similar model, where each patient’s trajectory represents the best linear unbiased prediction of their slope, derived using the “ranef” function in “lme4”.

To estimate the association of each standardized, log-transformed measure on admission with our primary outcome, mortality, and our secondary outcome, length of stay in the ICU, we performed logistic regression and negative binomial regression (using the R package “MASS”), respectively, including all available participants. Both were performed in a univariate manner, and p-values were adjusted for multiple testing, as described above. The odds ratio (OR) and incidence rate ratio (IRR) are presented, respectively, along with the 95% confidence interval (CI). To estimate the association of patient-specific measure trajectories with mortality and length of stay, we used a similar modelling approach, only multivariable models including the fixed effects of APACHE II and other measures of interest were also performed. To estimate the odds of mortality within high (above the median) and low (equal to or below the median) APACHE II strata, we modelled a measure by APACHE II interaction and present estimated marginal means of the exponentiated coefficient, calculated using the “emmeans” package in R.

Cross correlation analyses were performed to investigate temporal relationships among inflammatory mediators. Although blood samples were drawn Monday Wednesday and Friday, some patients are missing a blood sample due to time of admission or clinical events. In order to account for this, we linearly interpolated values for each cytokine on days without samples in cases where we had collected a minimum of 3 data points per patient. For each patient we computed the cross correlation function for every pair of inflammatory markers using the “acf” function in R package “stats”.

All analyses were performed in the R environment, version 4.0.2 (18).

## Results

### Characteristics of patients and summary of biomarker measures

Of the 41 patients recruited for our study, blood was obtained from 37 patients within 4 days of admission, and at a least one other time point, per enrolment criteria for this biomarker analysis. These 37 patients represent our analytical sample and are described in Table 1. Briefly, they were a median (interquartile range, IQR) of 67 (58.3-75.0) years old, 37.8% were female, the most common admitting diagnosis was pneumonia, the median (IQR) APACHE II score was 26 (21–31) and nearly half were admitted from an emergency department. The median (IQR) length of stay in hospital was 47 (25–80) days, and 40.5% died in the ICU or after transfer to a medical ward. A median of 5 (interquartile range: 3-8) blood samples were collected per patient (Supplemental figure 1). Among these 37 patients, 19 were randomized to placebo and 18 randomized to probiotics.

**Table 1:** Patient Characteristics This table summarizes the study patient characteristics. Data are summarized as the median (interquartile range) or count (frequency). Definitions: ICU, intensive care unit. OR, operating room.

|  | **Total (N=37)** |
|---|---|
| **Age** | 67 (58.3-75) |
| **Sex** |  |
| Female | 14 (38 %) |
| Male | 23 (62 %) |
| **Sample count** | 5 (3-8) |
| **Diagnosis** |  |
| Cardiovascular | 4 (11 %) |
| Chronic obstructive pulmonary disease | 2 (5 %) |
| Pneumonia | 14 (38 %) |
| Respiratory arrest | 2 (5 %) |
| Sepsis | 8 (22 %) |
| Other | 7 (19 %) |
| **APACHE II score** | 26 (21-31) |
| **Prior location** |  |
| Emergency department | 17 (46 %) |
| Other ICU/OR | 5 (14 %) |
| Ward | 15 (41 %) |
| **Total Length of stay** | 47 (25-80) |
| **Length of stay (ICU)** | 15 (7-21) |
| **Length of stay (Hospital)** | 33 (15-63) |
| **Mortality** |  |
| Alive | 22 (59 %) |
| Deceased | 15 (41 %) |

A total of 228 blood samples were collected and a panel of 15 biomarkers including white blood cells, bacterial products, nucleic acids, cytokines and acute phase proteins were analyzed (Table 2). Correlation analysis indicated that most measures were positively correlated (maximum negative correlation = -0.13), the strongest of which included IL-1β and IL-4 (r=0.73), IL-12p70 and IL-23 (r=0.67), IL-10 and TNF (r=0.59), IL-10 and IL-6 (r=0.58), IL-17α and IL-1β (r=0.57) and IL-12p70 and IL-17α (r=0.56) (Figure 1). Of the non-cytokine measures, cfDNA and CRP tended to correlate most strongly with the other biomarkers, mostly the cytokines. The distribution of each measure in patients on admission according to placebo versus probiotics treatment allocation can be found in Supplement Figure 2; no significant differences were observed after adjustment for multiple testing, and probiotics were not considered further in this analysis.

**Figure 1:**
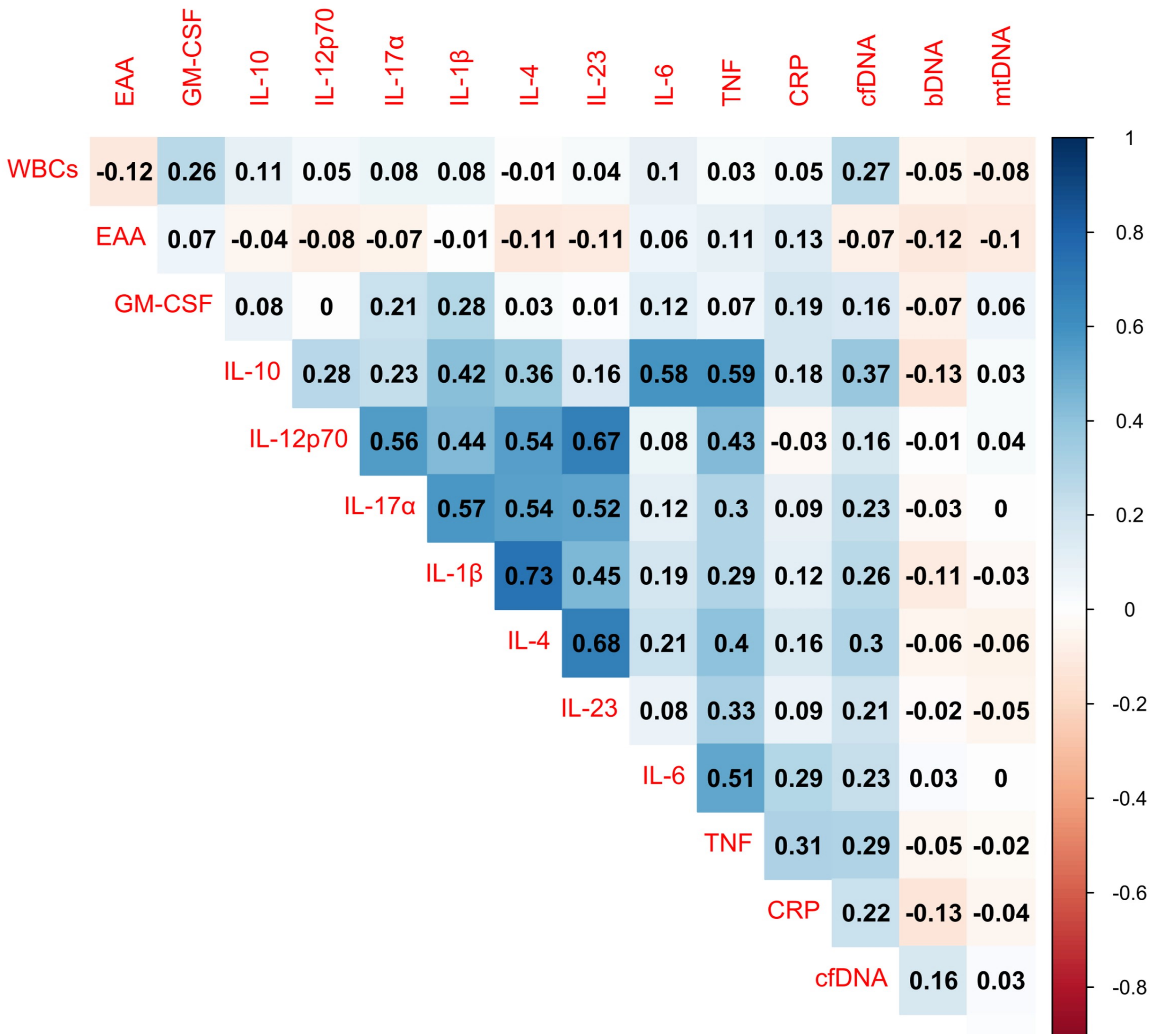
This figure displays the correlation amongst biomarker measures for all patients, across all time points (n=228). Pearson’s correlation between pairs of natural-log transformed measures is shown in each cell as well as depicted according to colour: blue indicates a positive correlation, and red the opposite. Zero indicates no correlation. Definitions: WBCs, white blood cells; EAA, endotoxin activity; IL, interleukin; GM-CSF, granulocyte-macrophage colony-stimulating factor; TNF, tumour necrosis factor; CRP, C-reactive protein; cfDNA, cell-free DNA; bDNA, bacterial DNA; mtDNA, mitochondrial DNA.

**Table 2:**
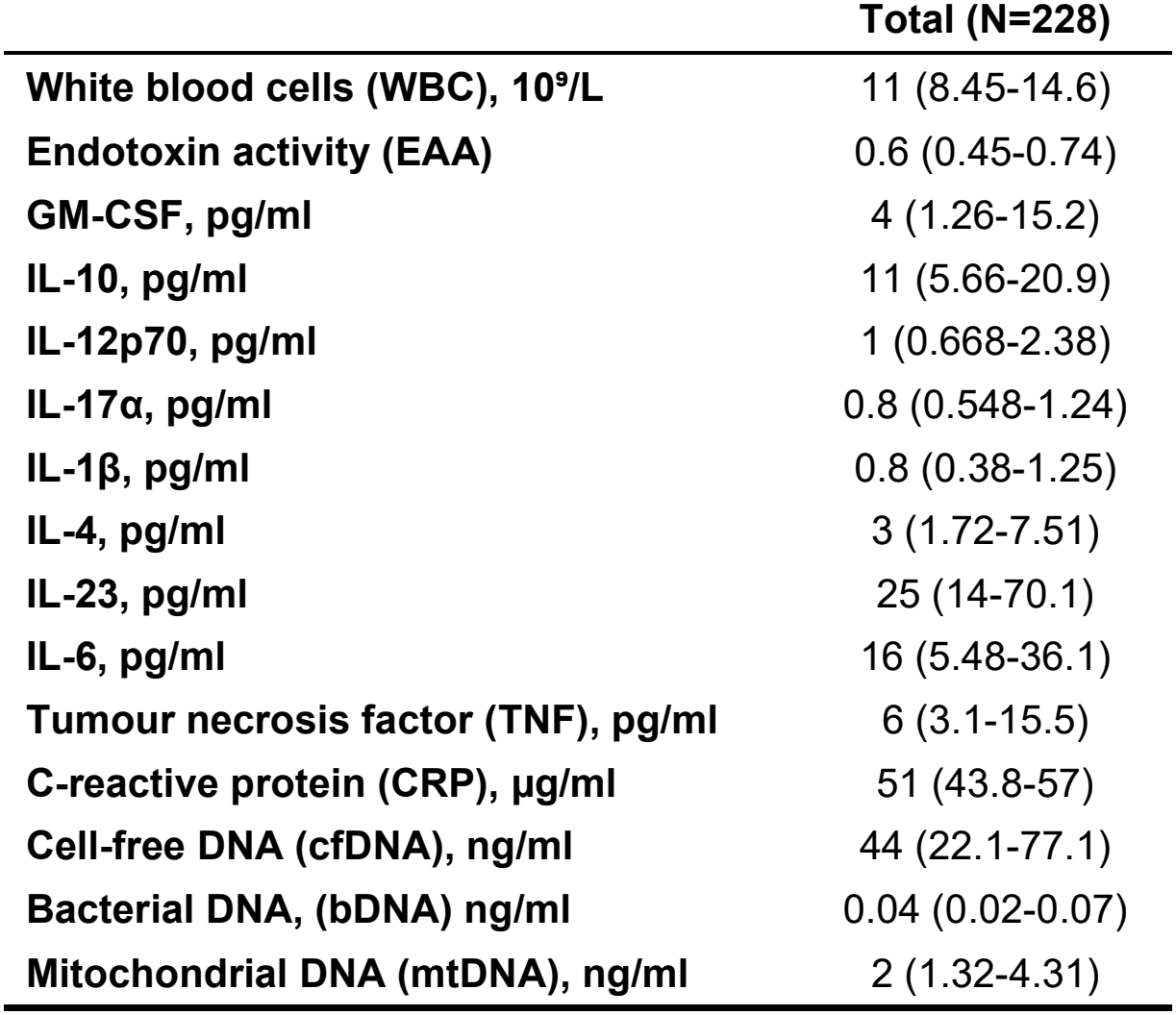
Biomarkers for All Study Patients Across All Time Points This table summarizes the biomarkers quantified for all study patients across all time points. Data summarized as the median (interquartile range). Missing data as follows: WBCs, 9%; EAA, 22%; CRP/cfDNA/bDNA/mtDNA<5%.

### Associations of admission biomarker levels with mortality and length of stay

To determine if the concentrations of biomarker measures within 4 days of admission were associated with our primary outcome, mortality, or our secondary outcome, length of stay in the ICU, we performed generalized linear regression (Figure 2). Only mtDNA was found to be significantly associated with mortality, where the odds decreased with every 1-standard deviation increase of the measure (OR [95% CI]= 0.38 [0.15, 0.95]). For our secondary outcome, only bDNA was significantly associated, where 1-standard deviation increase correlated with a 27% decrease in ICU length of stay (IRR [95% CI]= 0.73 [0.56, 0.96]). However, neither association remained significant after adjusting for multiple testing (mtDNA, q=0.59; bDNA, q=0.33).

**Figure 2:**
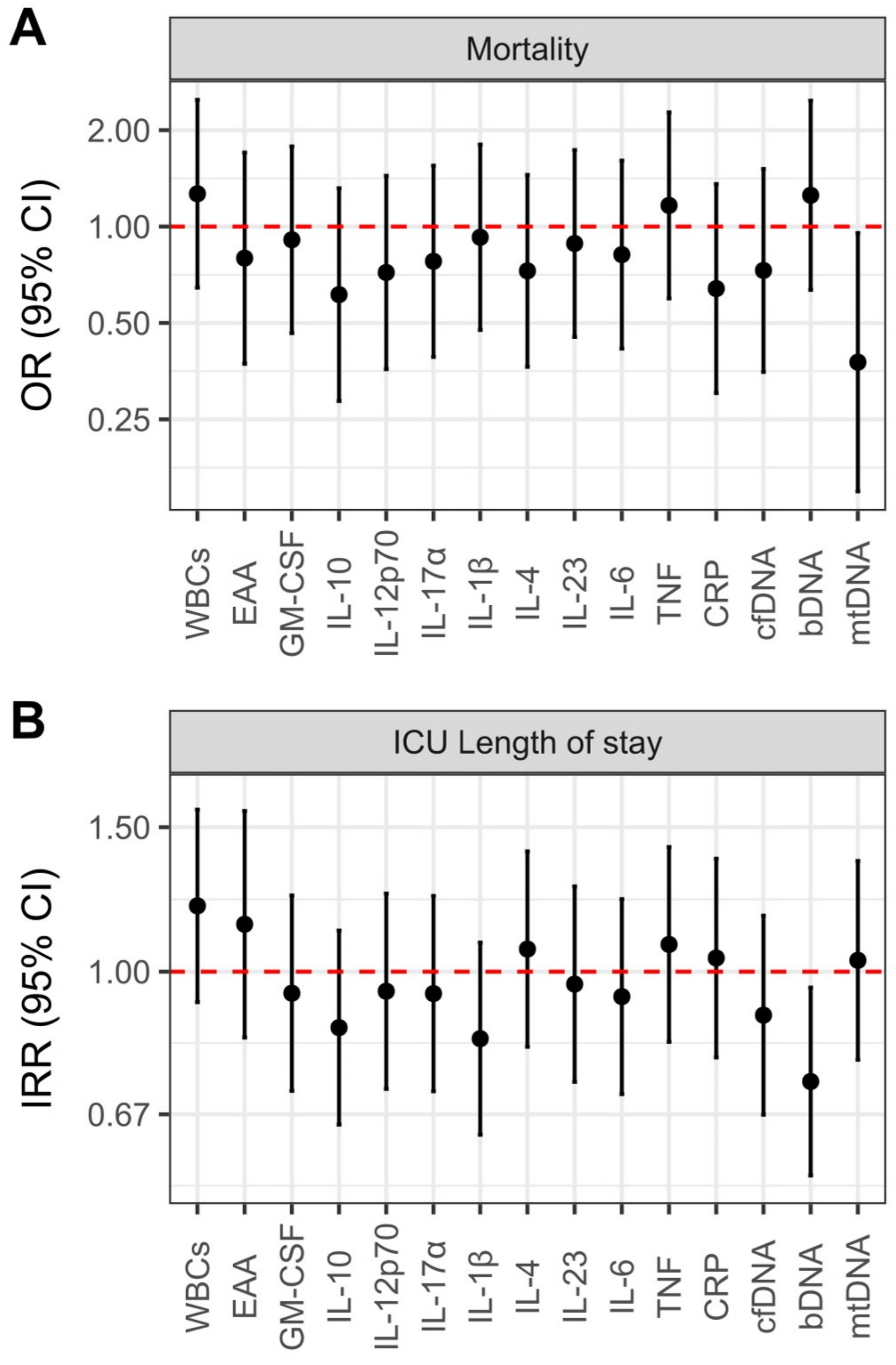
This shows associations of admission biomarker levels with health outcomes of critically ill patients. A) The odds ratio (OR) and 95% confidence interval (CI) of mortality and B) the incidence rate ratio (IRR) and 95% CI for length of stay in the ICU in relation to the standardized, log-transformed concentrations of each measure within 4 days of admission are presented. Overlap with the red, dotted line indicates no association. Definitions: WBCs, white blood cells; EAA, endotoxin activity; IL, interleukin; GM-CSF, granulocyte-macrophage colony-stimulating factor; TNF, tumour necrosis factor; CRP, C-reactive protein; cfDNA, cell-free DNA; bDNA, bacterial DNA; mtDNA, mitochondrial DNA.

### Trajectories of biomarker concentrations and associations with outcomes

Using linear mixed-models, we quantified the trajectory of each biomarker measure for patients who were discharged from hospital (Figure 3). We only performed this analysis in survivors as we wanted to identify measures whose change over time would represent the return to a homeostatic state, which would be related with positive health outcomes. Most analytes exhibited substantial variation over time, thereby yielding slopes that were close to zero. The exception were 4 measures, all of which decreased over time: IL-6 (β [95% CI]= -0.094 [-0.14, -0.06]), IL-10 (−0.082 [-0.13, -0.04]), cfDNA (−0.031 [-0.059, -0.005]) and TNF (−0.021 [-0.040, -0.002]). After adjusting for multiple-testing, only IL-6 and IL-10 remained significant (q<0.01).

**Figure 3:**
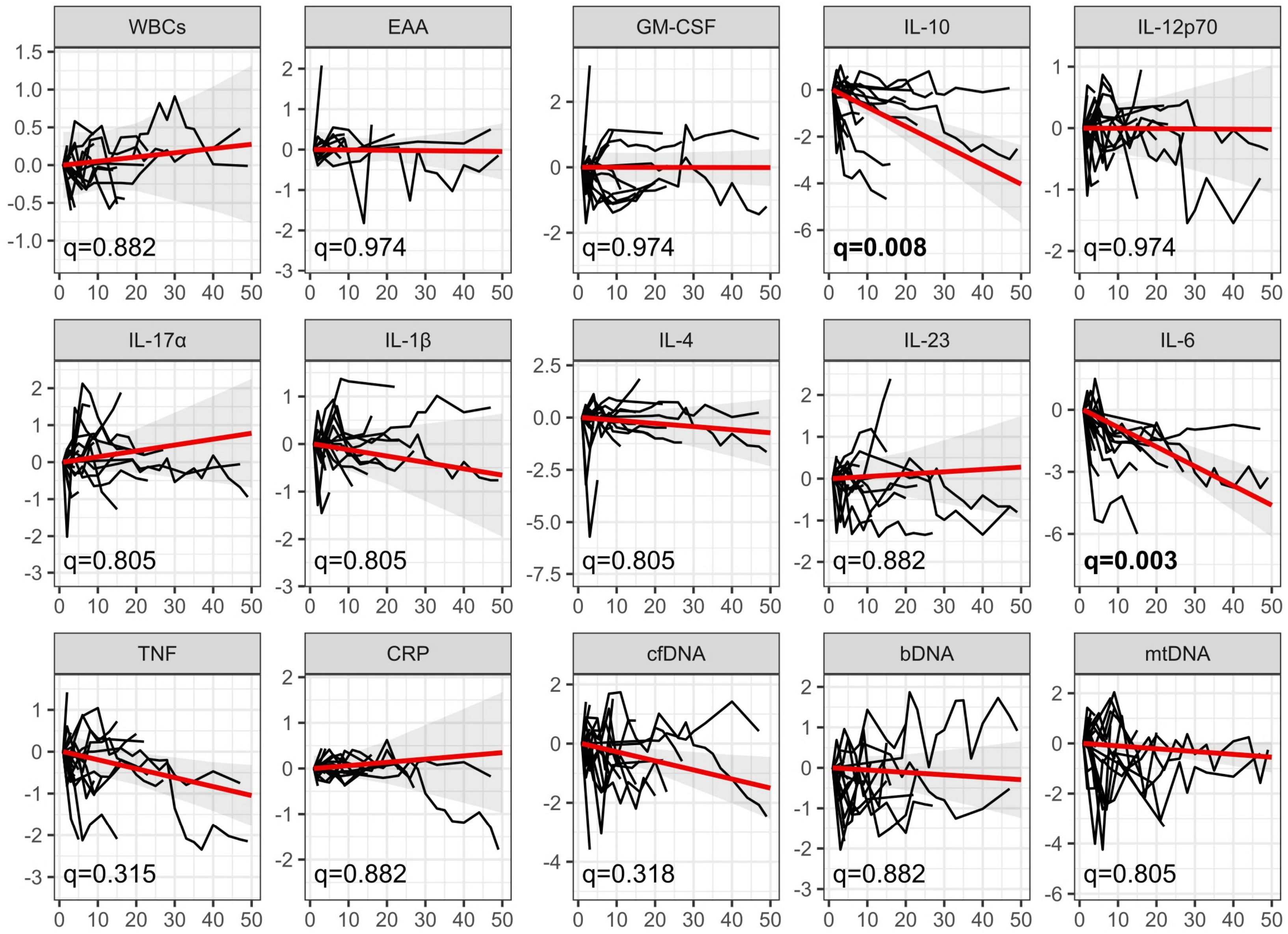
In these figures, we show trajectories of biomarker measures in survivors over the course of ICU admission. The levels of each standardized log-transformed measure for each surviving patient (n=22) were centred on their admission level and plotted over time (days, x-axis). Individual trajectories are shown in black, along with the average slope (red, solid line) and 95% confidence interval (shaded area). The significance of the slope is denoted by “q”, which is the FDR-adjusted p-value from the linear model. Definitions: WBCs, white blood cells; EAA, endotoxin activity; IL, interleukin; GM-CSF, granulocyte-macrophage colony-stimulating factor; TNF, tumour necrosis factor; CRP, C-reactive protein; cfDNA, cell-free DNA; bDNA, bacterial DNA; mtDNA, mitochondrial DNA.

Since IL-6 and IL-10 were the only measures whose average slope over the course of admission for survivors was statistically significant after adjusting for multiple testing, we proceeded to test the association of their patient-specific trajectories with mortality and length of stay. We found that increasing IL-6 and IL-10 over the course of admission was associated with an increased odds of mortality (Figure 4); specifically, for every 1-standard deviation increase in the slope of IL-6, the odds of mortality increased significantly by 4.7-times (95% CI, 1.7-23.2), whereas for IL-10, the odds increased by 2.1 times (95% CI, 0.96-5.74], albeit not significantly (Table 3). When adjusting these models for APACHE II (i.e., Model 2), estimates increased quite substantially (OR= 5.4 [1.8, 32.6] and 3.1 [1.3, 9.7], respectively), suggesting an interaction between cytokine slope and patient disease-severity. Interaction analysis supported this notion, as patients with an APACHE II score above the median (i.e., 27-46) exhibited associations between cytokine slope and mortality that were much smaller than those below (i.e., 6-26). For example, the odds ratio of mortality associated with IL-6 trajectory in the high APACHE II group was 3.5 (95% CI, 0.82-15.3) as compared to 7.8 (95% CI, 0.72-84.3) in the low group; for IL-10, associations in the high and low group were 1.4 (95% CI, 0.62-3.2) and 13.9 (95% CI, 1.04-185.0), respectively. However, in both cases the interaction lacked statistical significance (IL-6, p=0.58; IL-10, p=0.10).

**Figure 4:**
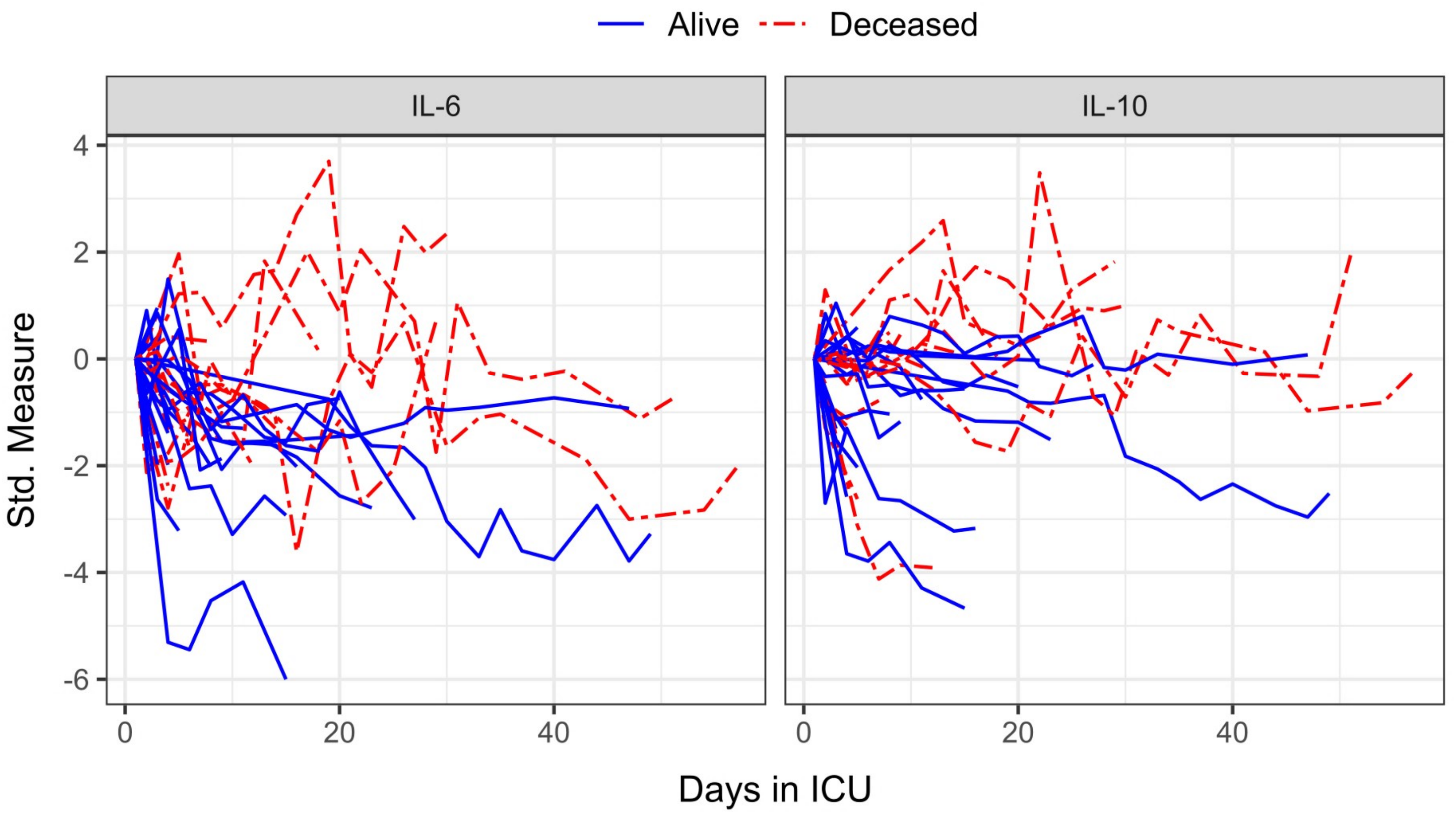
Individual trajectories of IL-6 and IL-10 over the course of admission, stratified by mortality status. Both measures were standardized and log-transformed prior to plotting. Definitions: IL, interleukin; Std, Standardized; ICU, intensive care unit.

**Table 3:** Associations Between IL-6 and IL-10 Trajectories and ICU Mortality and Length of Stay This table shows the association between the trajectory of IL-6 and IL-10 over the course of critical illness in the ICU with the outcomes of mortality in the ICU or after transfer to the ward and ICU length of stay (n=37). Models presented in this table include the fixed effect for the indicated standardized biomarker slope (presented) as well as the following: Model 1 represents a univariate model. Model 2, APACHE II; Model 3, APACHE II, IL-6 and IL-10. Definitions: OR, odds ratio; IRR, incidence rate ratio; CI, confidence interval.

|  | **Mortality (OR [95% CI])** |  | **Length of stay (IRR [95% CI])** |  |
|  | **IL-6** | **IL-10** | **IL-6** | **IL-10** |
|---|---|---|---|---|
| **Model 1** | 4.71 [1.65 , 23.32] | 2.09 [0.96 , 5.74] | 1.41 [1.13 , 1.78] | 1.34 [1.08 , 1.64] |
| **Model 2** | 5.39 [1.75 , 31.57] | 3.12 [1.31 , 9.71] | 1.41 [1.13 , 1.79] | 1.44 [1.13 , 1.85] |
| **Model 3** | 4.28 [1.04 , 32.17] | 1.37 [0.31 , 5.26] | 1.23 [0.87 , 1.75] | 1.22 [0.83 , 1.76] |

Regarding our secondary outcomes, for every 1-standard deviation increase in the slope of IL-6 and IL-10, the ICU length of stay increased significantly by 41% (95% CI, 1.13-1.78) and 34% (95% CI, 1.08-1.64), respectively, and maintained significance after adjusting for APACHE II score (Table 3); however, these associations were not significant when both cytokine slopes were modelled together (i.e., Model 3). This dependence between cytokine slope coefficients, which was also observed in models featuring mortality, suggests a possible mechanistic relationship between IL-6 and IL-10, where a change in one cytokine leads to a change in the other. To investigate this further, we performed cross-correlation analysis, which characterizes the time-lagged correlation profile between the two cytokines. In this case, the correlation between IL-6 and IL-10 was strongest when both measures were compared on the same day (i.e., time-lag of 0) and weakened as the interval between measures increased, suggesting that both cytokines are regulated by one or more independent upstream factors and not one another (Supplementary Figure 3).

## Discussion

In this study we evaluated whether the trajectories of immune and inflammatory biomarkers over the course of admission were associated with a risk of adverse outcomes. This is based on a pathological model wherein patients with the greatest severity of illness and risk of outcomes will be under incredible physiological stress as multiple biological systems respond to illness (i.e., marked by serum cytokines, CRP and leukocyte concentrations) and succumb to pathological pressure (i.e., marked by circulating bacterial products and nucleic acid levels). Subsequently, patients whose biomarkers return back toward homeostatic levels will have the greatest likelihood of a successful recovery. We found that over the course of admission to the ICU, the levels of immunomodulating biomarkers were quite variable in critically ill patients; accordingly, we did not observe any strong associations between biomarker levels at the time of admission with our outcomes of mortality and ICU length of stay. This finding contrasts with other studies that have shown immune-related biomarker concentrations, especially those of inflammatory etiology, to be significantly higher in patients who experienced adverse outcomes (19–24). This could be explained by the unique profile of our patient population or the fact that we classified admission blood draws as the first collection within 4 days of being admitted to the ICU. We did find that the trajectory at which IL-6 and IL-10 changed over time was significantly associated with both outcomes for IL-10 (and length of stay for IL-6), even after adjusting for disease severity as measured by the APACHE II score upon admission. Specifically, patients who exhibited a reduction in the concentration of both cytokines between first and last blood collection were less likely to die and more likely to have a shorter length of stay. This association with IL-6 has similarly been shown in other studies of severe infection and sepsis (10,21,25,26). Further, we found that the associations with mortality were modified by disease-severity, although not significantly so.

Both IL-6 and IL-10 have been previously examined as possible mediators of risk in critically ill patients, often in the context of their known pro-inflammatory (i.e., harmful) and anti-inflammatory (i.e., beneficial) roles, respectively. While this pathological dichotomy is attractive due to its simplicity, and even supported by evidence from interventions to mitigate severe illness (27–30), it is likely flawed for two reasons: first, elevated levels of both pro- (e.g., IL-6) and anti-inflammatory (e.g., IL-10) cytokines are commonly observed in critically ill patients (25,31–35), and second, certain pro-inflammatory cytokines, such as IL-6, are anti-inflammatory under some circumstances (36). Hence, it may be more informative to consider these biomarkers in light of the signalling pathways though which they function. In the case of IL-6 and IL-10, both signal through the pleiotropic STAT3 pathway, which functions to promote cytokine responses, immune activation and can lead to organ dysfunction during critical illness (37). Additionally, overactive signalling through STAT3 promotes feedback inhibition by inducing the expression of SOCS3 (37), a potently immunosuppressive factor that is critical to prevent immunopathology associated with sepsis (38), but can also function to render the host susceptible to viral respiratory infection (39,40). Thus, the reduction of IL-6 and IL-10 levels over time would be expected to correlate with reduced STAT3 activation and a more positive patient outcome.

Regarding the upstream mediators of IL-6 and IL-10 production, both are secreted by antigen-presenting cells and T-lymphocytes in response to signalling through NF-ĸB (41,42), which can be triggered by host-derived pro-inflammatory cytokines such as TNF, and small pathogen- or damage-derived molecules (i.e., PAMPs and DAMPs)(43). Interestingly, IL-10 expression can also be induced by IL-6 through c-MAF signalling (44), although our cross-correlation analysis suggests that IL-6 is not a principal mediator of IL-10 given that there was no evidence of a lagged-relationship. Thus, it would appear most likely that the pathological stress of critical illness, whether caused by injury, non-communicable disease or infection, is the major driver of these two cytokines. Regarding the underlying cause of cytokine induction, the pro-inflammatory state of critical illness prompting an ICU admission and the need for invasive mechanical ventilation is plausible in our sample marking severe pathophysiologic stress. Although few studies have investigated IL-10, circulating levels of IL-6 have been shown to be associated with the need for (45) and duration of (46) mechanical ventilation, and both circulating and bronchiolar lavage IL-6 concentrations are lower when a less harmful ventilation protocol featuring lower tidal volume and positive end-expiratory pressure (PEEP) is employed (47). It is likely that biomarker alterations in critically ill patients reflect underlying systemic responses, including immune-metabolic dysregulation and disease severity, as well as clinical interventions, rather than acting as isolated predictors of outcome (48).

Strengths of our study include the prospective design and serial sampling of patients, with a median of 5 samples collected per patient over the course of their ICU admission. Given our inclusion criterion of anticipated invasive mechanical ventilation for at least 72 h, the patients we enrolled were severely ill (mean APACHE II score of > 25). We analyzed 15 inflammatory-related cytokines and bacterial products on ICU admission to examine their association with length of ICU stay and mortality. We also recruited patients from 3 different ICUs, which increases the generalizability of our results.

However, our study is limited by a relatively modest sample size and a patient population that was fairly heterogenous with respect to admitting diagnosis and disease acuity, and we did not adjust for immune-modulating exposures such as corticosteroids. Furthermore, of 37 patients, 34 had infections upon ICU admission and all developed at least one infection over the course of their ICU stay. Thus, we are not able to distinguish immune responses due to infection from other conditions of critical illness, and these observations may not apply to less severely ill patients.

## Data Availability

Data access by PROSPECT investigators to the PROSPECT dataset will follow a submitted rationale, analysis plan and approval by the Steering Committee. Requests for access to the PROSPECT mechanistic substudy dataset by external investigators will be considered following a submitted rationale, analysis plan and approval by the Management Committee and research ethics boards as relevant. Requirements will be stipulated in a pre-specified data sharing agreement. Only de-identified trial data and standard operating procedures will be provided with data dictionaries.

## Conclusions

In this study, we showed that critically ill, mechanically ventilated patients whose elevated levels of IL-6 and IL-10 decreased over the course of ICU stay were more likely to recover and have a shorter length of stay than other patients, although not all associations were significant. We suggest that inflammatory biomarkers should not be interpreted alone based on single measurements, or based on measures over time, but need to be interpreted within a broader pathophysiological context, including clinical interventions and immune-response dynamics and their association with disease progression and recovery (49,50).

## Conflict of Interest

All authors were involved in the PROSPECT Trial in some capacity. The authors declare that the research was conducted in the absence of any commercial or financial relationships that could be construed as a potential conflict of interest.

## Author Contributions

### CRediT Criteria

**Chris P. Verschoor:** Conceptualization, Methodology, Validation, Formal analysis, Investigation, Data curation, Writing – original draft, Writing – review and editing, Visualization, Project administration

**Dessi Loukov:** Investigation, Data curation, and Writing – review and editing.

**Jennie Johnstone:** Conceptualization, Methodology, Investigation, Resources, Writing – original draft, Writing – review and editing, Supervision, Project administration, Funding acquisition

**Kyle E. Novakowski:** Methodology, Investigation, Data curation, and Writing – review and editing

**Avee Naidoo:** Investigation, Data curation, and Writing – review and editing

**Netusha Thevaranjan:** Investigation, Data curation, and Writing – review and editing

**Michael G. Dorrington:** Investigation, Data curation, and Writing – review and editing

**Mohammad M. Malik:** Investigation, Data curation, and Writing – review and editing

**Daphnée Lamarche**: Investigation, Data curation, and Writing – review and editing

**Maureen O. Meade:** Conceptualization, Methodology, Writing – review and editing, Funding acquisition

**John C. Marshall:** Conceptualization, Methodology, Investigation, Writing – review and editing, Funding acquisition

**François Lauzier:** Conceptualization, Methodology, Writing – review and editing

**Emmanuel Charbonney:** Conceptualization, Methodology, Writing – review and editing

**Tim Karachi:** Conceptualization, Methodology, Writing – review and editing, Funding acquisition

**Michael G. Surette:** Conceptualization, Methodology, Investigation, Data curation, Writing – original draft, Writing – review and editing, Supervision, Project administration, Funding acquisition

**Diane Heels-Ansdell:** Formal analysis, Writing – original draft, Writing – review and editing, Project administration

**Ben Bolker:** Formal analysis, Writing – review and editing

**Nicole Zytaruk:** Conceptualization, Data curation, Writing – original draft, Writing – review and editing, Supervision, Project administration, Funding acquisition

**Deborah J. Cook:** Conceptualization, Methodology, Investigation, Resources, Writing – original draft, Writing – review and editing, Supervision, Funding acquisition

**Dawn ME Bowdish:** Conceptualization, Methodology, Validation, Formal analysis, Investigation, Data curation, Writing – original draft, Writing – review and editing, Visualization, Supervision, Project administration, Funding acquisition

## Funding

This trial was funded by the Physician Services Incorporated (#2005237) and Hamilton Academic Health Sciences Organization (#20004818), as well as St. Joseph’s Healthcare Hamilton and McMaster University. The manufacturers of *L. rhamnosus GG* (iHealth) donated the blinded study product. The funders and sponsors had no role in the design and conduct of the study, including collection, management, analysis and interpretation of the data.

## Acknowledgments

This trial was designed by the PROSPECT Steering Committee for the Canadian Critical Care Trials Group. Clinical Trial Registration: PROSPECT (<u>Pro</u>biotics: Prevention of <u>S</u>evere <u>P</u>neumonia and <u>E</u>ndotracheal <u>C</u>olonization <u>T</u>rial): NCT02462590. We are grateful to Ms France Clarke, Lori Hand and Ellen McDonald for their help procuring samples for this study. We appreciate all the patients and family members who enabled this study. CPV is supported as the HSN Foundation Research Chair in Healthy Aging. DL, AN, and NT were supported from scholarships from the Canadian Institutes of Health Research. KN was supported by a scholarship from the National Science and Engineering Research Council. JCM holds the Unity Health Chair in Trauma Research. FL is a recipient of a Research Career Award from the Fonds de la recherche du Québec-Santé. MS is supported by a Canada Research Chair in Interdisciplinary Microbiome Research. DJC is supported by a Chair in Critical Care Research Transfer by the Canadian Institutes of Health Research. DMEB is supported by a Canada Research Chair in Aging & Immunity. Work in the Bowdish lab is supported by the McMaster Immunology Research Centre and the M. G. DeGroote Institute for Infectious Disease Research and funded by the Canadian Institutes of Health Research and the National Science and Engineering Research Council. We would like to thank Spectral Medical Incorporated for the donation of the endotoxin assays. We appreciate the pre-submission peer-review of this manuscript by Drs. Alison Fox-Robichaud and David Williamson.

## Data Availability Statement

Data access to the PROSPECT dataset by PROSPECT investigators will follow a submitted rationale, analysis plan and approval by the Steering Committee and research ethics board approval as relevant. Requests for access to the PROSPECT mechanistic substudy dataset by external investigators will be considered following a submitted rationale, analysis plan and approval by the Management Committee and research ethics boards as relevant. Requirements will be stipulated in a pre-specified data sharing agreement. Only de-identified data and standard operating procedures will be provided with data dictionaries.

## Notes

### Competing Interest Statement

The authors have declared no competing interest.

### Clinical Trial

NCT02462590

### Author Declarations

Ethics approval was obtained by the Hamilton Integrated Research Ethics Board (HiREB # 15-322)

