## Supplementary Material for "Trajectories of inflammatory markers in mechanically ventilated critically ill patients"

---

**Supplementary Table 1:** Logistic Regression Describing IL-6 and IL-10 Trajectory by APACHE II Category

| | **Mortality (IL-6)** | | | **Mortality (IL-10)** | | |
|---|---|---|---|---|---|---|
| *Predictors* | *Odds Ratios* | *CI* | *p* | *Odds Ratios* | *CI* | *p* |
| sIL6 | 7.81 | 1.39 – 221.40 | 0.09 | | | |
| APACHE II [HI] | 2.00 | 0.42 – 10.07 | 0.38 | 2.92 | 0.66 – 15.65 | 0.176 |
| sIL6 * APACHE II [HI] | 0.45 | 0.01 – 6.47 | 0.58 | | | |
| sIL10 | | | | 13.88 | 1.78 – 402.06 | **0.046** |
| sIL10 * APACHE II [HI] | | | | 0.10 | 0.00 – 0.98 | 0.1 |
| Observations | 37 | | | 37 | | |
| $R^2$ Tjur | 0.28 | | | 0.201 | | |

**Legend for Supplementary Table 1:** This table shows the results of logistic regression describing the association of mortality with the trajectory of IL-6 (left) and IL-10 (right) by APACHE II category. The interaction describes how the association with mortality differs between patients designated as having a low or high APACHE II score. Estimates for APACHE II represent the difference between HI and LO (i.e., stratified by the median) group. Definitions: sIL6, slope of IL-6; sIL10, slope of IL10; [HI], estimates for the high group, relative to the low group; CI, confidence interval; p, p-value.

**Supplemental Figure 1:** Distribution of sample collection over time for the patient population.

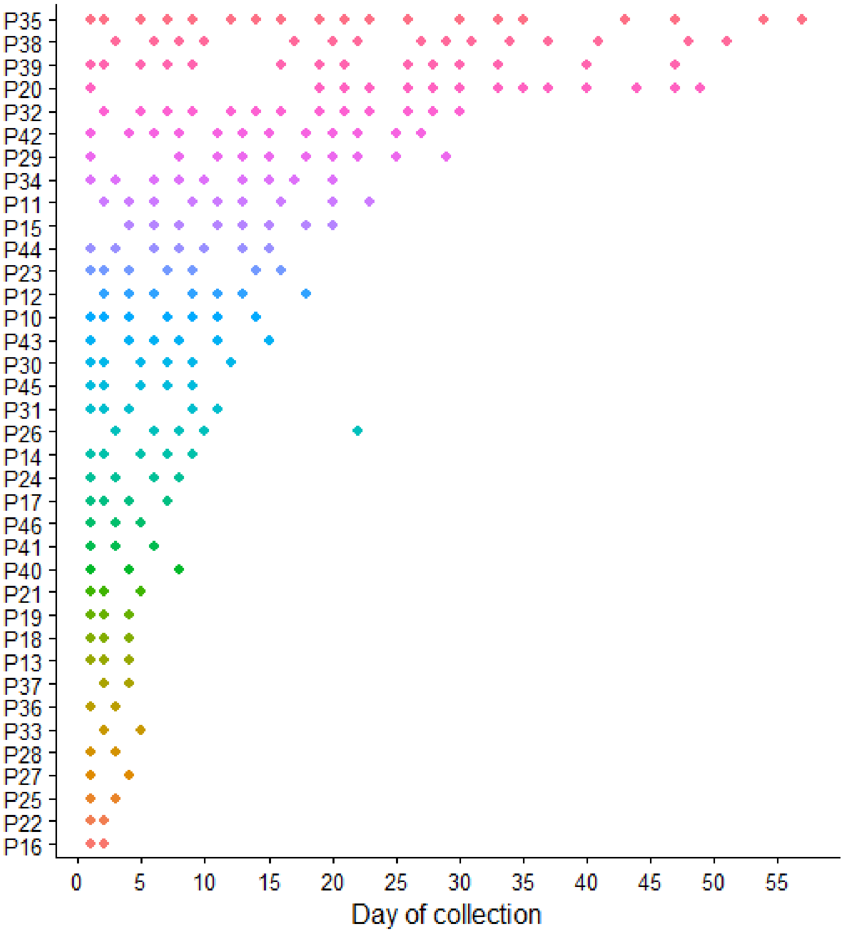



**Legend for Supplementary Figure 1:** This figure shows when each blood sample was collected for every patient considered in our analyses. Day of collection is relative to the date of admission. Unique colours are arbitrarily provided to each patient.

**Supplemental Figure 2:** Biomarkers at ICU Admission in Patients Allocated to Probiotics or Placebo

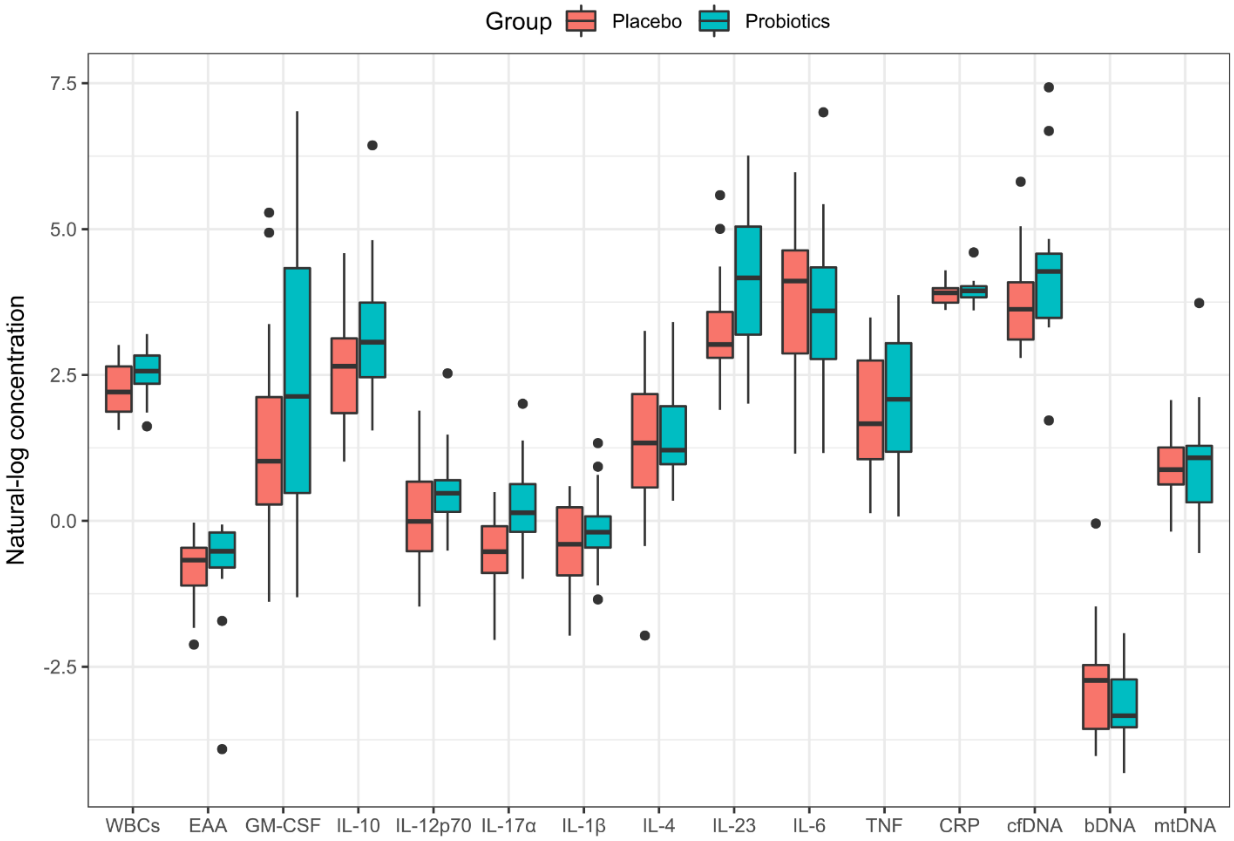


**Legend for Supplemental Figure 2:** This figure shows biomarker levels at ICU admission, displayed according to randomized allocation to either probiotic or placebo treatment. Log concentration of patients in either group are shown as boxplots, which represent the median, $25^{th}$ and $75^{th}$ percentile and minimum/maximum, omitting outliers (shown as black dots). Similarity in log-concentration distribution between groups indicate no effect of treatment on those biomarkers.

**Supplementary Figure 3:** Cross-correlation Analysis Describing Time-lagged Relationship Between IL-6 and IL-10 Over the ICU Admission, Stratified by Mortality

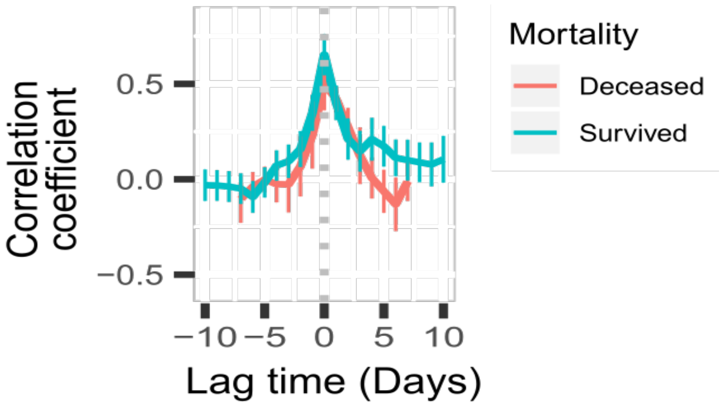


**Legend for Supplemental Figure 3:** This figure shows the relationship between IL-6 and IL-10 over the course of admission for patients that died or were discharged. Specifically, the relationship is estimated in a time-lagged fashion, which suggests a temporal relationship between them. For example, the peak correlation at zero suggests that both biomarkers are induced at the same time, and may be independent.
